# Angiographic collateral status and treatment effects of balloon guide catheter during endovascular thrombectomy: a post hoc analysis of the PROTECT-MT trial

**DOI:** 10.64898/2026.12.29.26371730

**Authors:** Pengfei Xing, Fang Shen, Renjun Gu, Hongjian Shen, Xuan Zhu, Meihua Huyan, Hao Wang, Meng Zhang, Lei Zhang, Zifu Li, Xiaoxi Zhang, Yu Zhou, Yongwei Zhang, Pengfei Yang, Jianmin Liu, PROTECT-MT investigators

## Abstract

**Background and Purpose:** In PROTECT-MT, balloon guide catheter (BGC) resulted in worse functional outcomes than conventional guide catheter during endovascular thrombectomy. Whether angiographic collateral status modifies this treatment effect remains uncertain.

**Methods:** Patients enrolled in the PROTECT-MT trial with available collateral grades were included. Collaterals were classified on pre-thrombectomy digital subtraction angiography as good (grades 2-4) or poor (grades 0-1) using the American Society of Interventional and Therapeutic Neuroradiology/Society of Interventional Radiology scale. The primary outcome was the 90-day modified Rankin Scale (mRS) score. Treatment effects were estimated using ordinal logistic regression adjusted for some factors, and effect modification was assessed using a treatment-by-collateral interaction term.

**Results:** Of 329 randomized patients, 309 (93.9%) were analyzed (219 with good and 90 with poor collaterals). Adjusted common odds ratios for better 90-day mRS scores with BGC versus conventional guide catheter were 0.85 (95% CI, 0.52-1.36) and 0.68 (95% CI, 0.32-1.44), respectively (*P*_interaction_=0.633). For mRS scores of 0-4, adjusted odds ratios were 0.49 (95% CI, 0.26-0.93) and 0.56 (95% CI, 0.21-1.48), respectively (*P*_interaction_=0.808). Time from puncture to successful reperfusion was longer with BGC (adjusted geometric mean ratios, 1.25 [95% CI, 1.06-1.49] and 1.44 [95% CI, 1.10-1.88]; *P*_interaction_=0.409). No significant interactions were detected for 90-day mortality, any intracranial hemorrhage, or symptomatic intracranial hemorrhage.

**Conclusions:** This exploratory analysis did not identify significant effect modification by angiographic collateral status. Given early trial termination and limited precision, clinically important effect modification cannot be excluded. These findings do not support collateral status alone as a basis for guide catheter selection.

## Introduction

Endovascular thrombectomy (EVT) is the standard of care for eligible patients with acute ischemic stroke due to anterior circulation large vessel occlusion (LVO).^1,2^ Despite substantial advances in reperfusion therapy, a considerable proportion of patients do not achieve functional independence at 90 days.^3,4^ Optimizing thrombectomy techniques and device selection therefore remains clinically important. Previous observational studies and meta-analyses have associated the use of balloon guide catheters (BGCs) with higher rates of successful reperfusion, fewer distal emboli, and better functional outcomes.^5–7^ However, the PROTECT-MT (Proximal Temporary Occlusion Using Balloon Guide Catheter for Mechanical Thrombectomy) randomized trial, which was terminated early because of safety concerns, demonstrated worse 90-day functional outcomes with BGC than with conventional guide catheter.^8^ Furthermore, the ProFATE randomized trial did not demonstrate a significant improvement in functional outcomes with temporary proximal flow arrest, despite improvements in selected angiographic outcomes.^9^ These findings highlight the uncertainty regarding the optimal use of BGC during EVT.

Collateral circulation plays a critical role in maintaining cerebral perfusion and limiting ischemic injury in patients with LVO.^10,11^ Favorable collateral status has been associated with better functional outcomes and may facilitate thrombus retrieval by increasing retrograde pressure distal to the occlusion.^10,12^ Collateral status has also been investigated as a potential modifier of treatment effects in patients undergoing reperfusion therapy.^10,13^ Although temporary proximal flow arrest with a BGC may facilitate thrombus retrieval and reduce distal embolization, it may also compromise collateral perfusion and exacerbate ischemic injury.^8,14^ This potential trade-off raises the question of whether the balance between the procedural benefits and potential risks of BGC use varies according to collateral status. However, whether angiographic collateral status modifies the efficacy and safety of BGC use during EVT remains unclear.

Therefore, we conducted a post hoc analysis of the PROTECT-MT randomized trial to investigate whether prethrombectomy angiographic collateral status modifies the treatment effects of BGC versus conventional guide catheter on functional, angiographic, and safety outcomes in patients with acute ischemic stroke due to anterior circulation LVO.

## Methods

### Study design and participants

This study was a post hoc analysis of the PROTECT-MT (Proximal Temporary Occlusion Using Balloon Guide Catheter for Mechanical Thrombectomy) trial, a multicenter, open-label, blinded-endpoint randomized controlled trial conducted at 28 hospitals in China. The trial design, methodology, and primary results have been previously published.^8^ Briefly, adult patients with acute ischemic stroke due to anterior circulation large vessel occlusion who were eligible for endovascular thrombectomy (EVT) within 24 hours of symptom onset were randomly assigned in a 1:1 ratio to undergo EVT using either a balloon guide catheter (BGC) or a conventional guide catheter. Patients were enrolled between February 7 and November 13, 2023. The trial was prematurely terminated on the recommendation of the independent data and safety monitoring board because of safety concerns. For the present analysis, we included randomized participants with available pre-thrombectomy angiographic collateral grades and 90-day modified Rankin Scale (mRS) scores. Patients with insufficient angiographic data for collateral assessment were excluded.

The PROTECT-MT trial was approved by the ethics committees of the participating centers and the relevant regulatory authorities. Written informed consent was obtained from all participants or their legally authorized representatives before enrollment. The parent trial was registered at ClinicalTrials.gov (NCT05592054).

### Angiographic assessment of collateral status

Collateral status was assessed by the imaging core laboratory on digital subtraction angiography obtained before thrombectomy using the American Society of Interventional and Therapeutic Neuroradiology/Society of Interventional Radiology (ASITN/SIR) collateral flow grading system.^15^ Collateral flow was graded on a 5-point scale: grade 0, no visible collateral flow to the ischemic territory; grade 1, slow collateral flow to the periphery of the ischemic territory with persistent perfusion defects; grade 2, rapid collateral flow to the periphery of the ischemic territory with partial territorial filling; grade 3, slow but complete collateral filling of the ischemic territory by the late venous phase; and grade 4, rapid and complete collateral filling of the entire ischemic territory through retrograde perfusion. For the present analysis, collateral status was categorized as poor (ASITN/SIR grades 0-1) or good (grades 2-4).

### Outcomes

The primary outcome was functional status at 90 days after randomization, assessed using the full ordinal distribution of the mRS score, ranging from 0 (no symptoms) to 6 (death). Secondary clinical outcomes included dichotomized mRS scores at 90 days (0-1 versus 2-6, 0-2 versus 3-6, 0-3 versus 4-6, 0-4 versus 5-6, and 0-5 versus 6), National Institutes of Health Stroke Scale (NIHSS) scores at 24 hours and 5 to 7 days or hospital discharge, and the EuroQol 5-Dimension 5-Level (EQ-5D-5L) index at 90 days.

Secondary angiographic and procedural outcomes included successful reperfusion on initial angiography (expanded Thrombolysis in Cerebral Infarction [eTICI] grade ≥2b); first-pass and final reperfusion assessed at eTICI thresholds of ≥2b, ≥2c, and 3; successful reperfusion (eTICI ≥2b) within 45 minutes of arterial access; time from groin puncture to successful reperfusion (eTICI ≥2b and ≥2c); and the number of thrombectomy attempts.

Safety outcomes included all-cause mortality at 90 days, any intracranial hemorrhage, symptomatic intracranial hemorrhage according to the Heidelberg Bleeding Classification,^16^ and procedural complications, including vessel dissection, contrast extravasation, distal embolization, embolization into a new territory, vascular access complications, and vasospasm.

### Statistical analysis

Analyses were conducted according to the original randomized treatment assignment among participants included in the present analysis. Continuous variables are presented as medians with interquartile ranges, and categorical variables as frequencies and percentages. Baseline characteristics were compared between collateral strata using the Mann-Whitney U test for continuous variables and the *χ*^2^ test or Fisher exact test, as appropriate, for categorical variables.

The primary outcome was analyzed using ordinal logistic regression, with treatment effects expressed as adjusted common odds ratios (acORs) and corresponding 95% confidence intervals (CIs) for a shift toward better functional outcomes across the full range of mRS scores. Models were adjusted for age, baseline NIHSS score, prestroke mRS score, time from symptom onset to randomization, and preferred thrombectomy strategy, consistent with the core prognostic covariates used in the parent trial.

Binary efficacy and safety outcomes were analyzed using logistic regression with the same adjustment variables, where feasible, and are reported as adjusted odds ratios (aORs) with 95% CIs. Treatment effects for NIHSS scores and the EQ-5D-5L index are reported as adjusted mean differences with 95% CIs. Procedural time outcomes were analyzed using exploratory log-linear regression models, with treatment effects expressed as adjusted geometric mean ratios and corresponding 95% CIs.

To investigate whether collateral status modified the effect of treatment, a treatment-by-collateral status interaction term was included in the regression models. Treatment effect estimates and corresponding 95% CIs were reported separately for each collateral stratum, together with *P* values for interaction. For outcomes with sparse events that precluded reliable model-based estimation, descriptive statistics are presented. An acOR or aOR greater than 1 indicated a treatment effect favoring BGC use for functional outcomes and other favorable binary outcomes. For adverse events, an aOR greater than 1 indicated higher odds of the event with BGC use. A geometric mean ratio greater than 1 indicated a longer procedural time with BGC use. All tests were 2-sided, with a nominal significance threshold of *P*<0.05. Given the post hoc nature of this analysis and the limited sample size, all subgroup and interaction analyses were considered exploratory.

In an additional exploratory post hoc sensitivity analysis, ASITN/SIR collateral grade was modeled as an ordered numeric variable (0–4), centered at grade 2, rather than dichotomized. Models included randomized treatment, centered grade, their product term, age, baseline NIHSS score, prestroke mRS score, time from symptom onset to randomization, and preferred thrombectomy strategy (categorical). Outcomes and models followed the main analysis: proportional-odds logistic regression for ordinal mRS, logistic regression for binary outcomes, linear regression for NIHSS and EQ-5D-5L, and log-linear regression for positive procedural times and thrombectomy attempts. Outcome-specific available cases were analyzed. The treatment coefficient estimates the adjusted BGC effect at grade 2; the interaction coefficient tests a linear change in treatment effect per 1-grade increase on the relevant model scale. Wald 95% CIs and 2-sided tests (t tests for linear models) were used; no multiplicity adjustment was applied. Statistical analyses were performed using R software, version 4.4.1.

## Data availability

Individual patient data cannot be made available under Chinese law because we did not obtain patients’ approval for sharing individual patient data, even in coded form. However, all syntax files and output of statistical analyses will be made available on reasonable request.

## Results

### Study Population and Baseline Characteristics

Of the 329 patients randomized in the PROTECT-MT trial, 309 (93.9%) were included in the present analysis, and 20 were excluded because of insufficient angiographic data for collateral assessment. Among the included patients, 219 had good collaterals (ASITN/SIR grades 2-4), of whom 102 were assigned to the BGC group and 117 to the conventional guide catheter group; 90 had poor collaterals (ASITN/SIR grades 0-1), of whom 52 were assigned to the BGC group and 38 to the conventional guide catheter group (**Figure 1**). Data on the primary outcome were available for all 309 patients.

**Figure 1.**
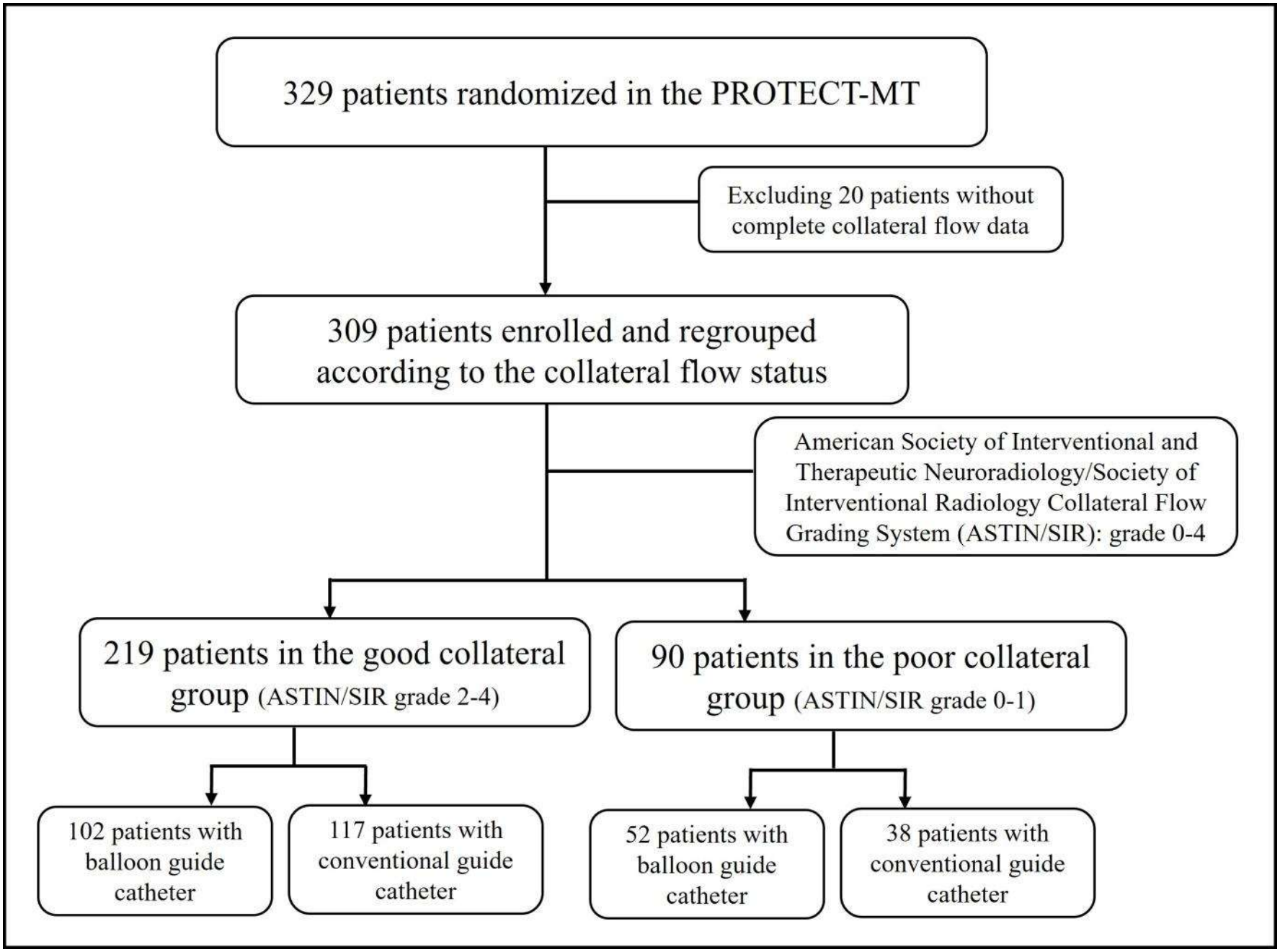
Flowchart of patient selection of patients in this study. PROTECT-MT, Proximal Temporary Occlusion using Balloon Guide Catheter for Mechanical Thrombectomy.

Compared with patients with poor collaterals, those with good collaterals were younger (median age, 67 versus 71.5 years; *P*=0.010), had lower baseline NIHSS scores (median, 14 versus 16; *P*=0.013), and had a lower prevalence of atrial fibrillation (37.0% versus 52.2%; *P*=0.014). The distribution of stroke etiology differed between collateral strata (*P*=0.038), with a higher proportion of intracranial atherosclerosis/large artery atherosclerosis (35.6% versus 21.1%) and a lower proportion of cardioembolism (42.5% versus 58.9%) among patients with good collaterals. Other baseline characteristics are presented in **Table 1**.

**Table 1.** Baseline characteristics by collateral status.

| Characteristic | Good collateral group<br>(ASTIN/SIR grade 2-4; *n*=219) | Poor collateral group<br>(ASTIN/SIR grade 0-1; *n*=90) | *P* value |
|---|---|---|---|
| Age, years | 67 (57-75) | 71.5 (64-77) | 0.010 |
| Sex, n (%) |  |  | 0.620 |
| Male | 138 (63.0) | 54 (60.0) |  |
| Female | 81 (37.0) | 36 (40.0) |  |
| Randomised to BGC, n (%) | 102 (46.6) | 52 (57.8) | 0.074 |
| Baseline NIHSS score, median (IQR) | 14 (10-19) | 16 (12-20) | 0.013 |
| Prestroke mRS score, median (IQR) | 0 (0-0) | 0 (0-0) | 0.567 |
| Systolic blood pressure, mmHg | 138 (124.5-154) | 140 (125.2-156.8) | 0.440 |
| Onset to randomisation, min | 378 (226-630.5) | 325 (208.2-537.5) | 0.130 |
| Onset to groin puncture, min | 365 (250.5-623.5) | 334 (222-544.2) | 0.256 |
| Onset to start of alteplase, min<sup>*</sup> | 145.5 (98.5-184.5) | 148.5 (99.8-169.5) | 0.795 |
| Use of intravenous thrombolysis, n (%) | 53 (24.2) | 19 (21.1) | 0.559 |
| Medical history, n (%) |  |  |  |
| Hypertension | 137 (62.6) | 59 (65.6) | 0.619 |
| Atrial fibrillation | 81 (37.0) | 47 (52.2) | 0.014 |
| Diabetes mellitus | 61 (27.9) | 20 (22.2) | 0.306 |
| Previous ischaemic stroke | 36 (16.4) | 14 (15.6) | 0.848 |
| Cause of stroke, n (%) |  |  | 0.038 |
| ICAS/LAA | 78 (35.6) | 19 (21.1) |  |
| Cardioembolism | 93 (42.5) | 53 (58.9) |  |
| Undetermined | 25 (11.4) | 11 (12.2) |  |
| Other | 23 (10.5) | 7 (7.8) |  |
| Intracranial occlusion site, n (%) |  |  | 0.312 |
| ICA | 48 (21.9) | 28 (31.1) |  |
| M1 | 145 (66.2) | 50 (55.6) |  |
| M2 | 22 (10.0) | 12 (13.3) |  |
| ASTIN/SIR grade, median (IQR) | 3 (2-3) | 1 (1-1) | <0.001 |

*Notes:* Values are median (IQR) or n (%). ASTIN/SIR, the American Society of Interventional and Therapeutic Neuroradiology/Society of Interventional Radiology Collateral Flow Grading System; BGC, balloon guide catheter; ICAS/LAA, intracranial atherosclerosis/large-artery atherosclerosis; NIHSS, National Institutes of Health Stroke Scale; ICA, internal carotid artery; M1, middle cerebral artery M1 segment; M2, middle cerebral artery M2 segment. *P* values compare poor versus good collateral status and are from Mann-Whitney U, chi-square, or Fisher exact tests as appropriate. <sup>\*</sup>Onset-to-alteplase time is shown among patients with available thrombolysis timing.

### Primary Outcome

The distributions of 90-day mRS scores according to collateral status and treatment assignment are shown in **Figure 2**. The adjusted common odds ratio (acOR) for a shift toward better functional outcomes with BGC versus conventional guide catheter was 0.85 (95% CI, 0.52-1.36; *P*=0.494) in patients with good collaterals and 0.68 (95% CI, 0.32-1.44; *P*=0.316) in those with poor collaterals. Although the point estimates favored conventional guide catheters in both collateral strata, there was no statistically significant treatment-by-collateral interaction (*P* for interaction=0.633) (**Table 2**).

**Figure 2.**
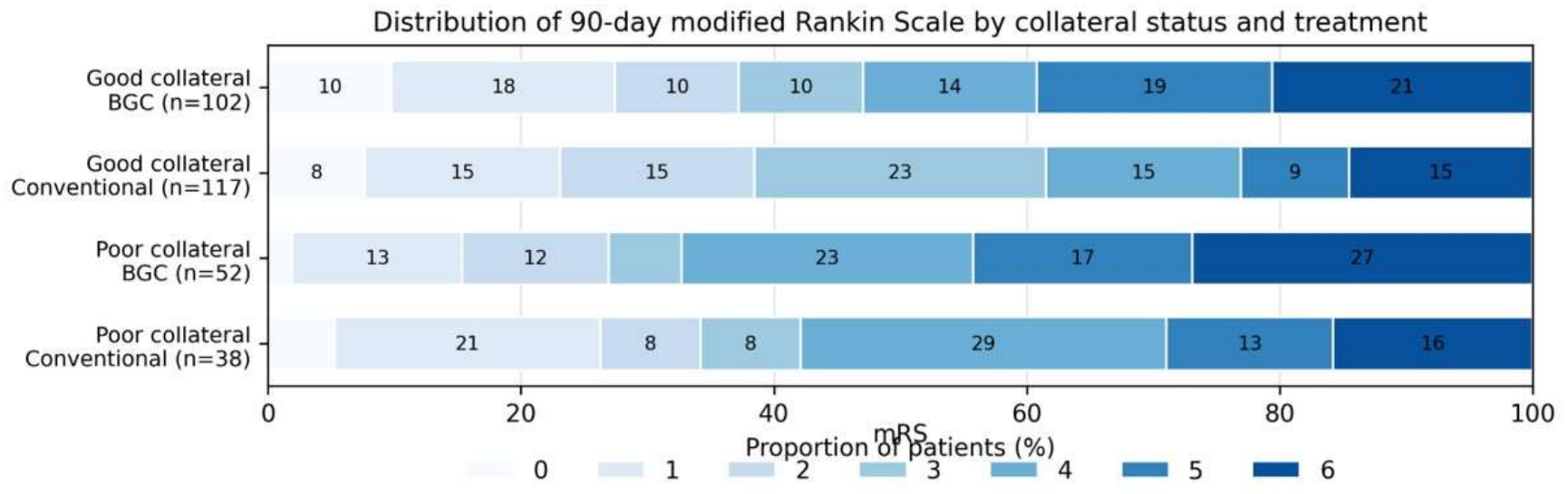
Distribution of 90-day modified Rankin Scale scores by collateral status and treatment. Notes: Numbers within bars indicate percentages when the segment is sufficiently large for display. BGC, balloon guide catheter; mRS, modified Rankin Scale. The adjusted common ORs (95% CI) for better mRS with BGC were 0.85 (0.52-1.36) in good collateral group and 0.68 (0.32-1.44) in poor collateral.

**Table 2.** Adjusted treatment effects and interaction by collateral subgroup.

| Outcome | Good collateral group |  |  |  | Poor collateral group |  |  |  | *P* for interaction |
|  | BGC | Conventional guide catheter | Adjusted effect (95% CI) | *P* | BGC | Conventional guide catheter | Adjusted effect (95% CI) | *P* |  |
|---|---|---|---|---|---|---|---|---|---|
| Primary outcome:<br>90-day mRS | 4 (1-5) | 3 (2-4) | 0.85 (0.52-1.36) | 0.494 | 4 (2-6) | 4 (1.2-5) | 0.68 (0.32-1.44) | 0.316 | 0.633 |
| Secondary outcome: |  |  |  |  |  |  |  |  |  |
| mRS 0-1 at 90 days | 28 (27.5) | 27 (23.1) | 1.55 (0.80-3.01) | 0.192 | 8 (15.4) | 10 (26.3) | 0.53 (0.17-1.62) | 0.264 | 0.106 |
| mRS 0-2 at 90 days | 38 (37.3) | 45 (38.5) | 1.09 (0.61-1.97) | 0.769 | 14 (26.9) | 13 (34.2) | 0.78 (0.29-2.06) | 0.613 | 0.560 |
| mRS 0-3 at 90 days | 48 (47.1) | 72 (61.5) | 0.58 (0.33-1.04) | 0.066 | 17 (32.7) | 16 (42.1) | 0.73 (0.29-1.84) | 0.508 | 0.680 |
| mRS 0-4 at 90 days | 62 (60.8) | 90 (76.9) | 0.49 (0.26-0.93) | 0.029 | 29 (55.8) | 27 (71.1) | 0.56 (0.21-1.48) | 0.245 | 0.808 |
| mRS 0-5 at 90 days | 81 (79.4) | 100 (85.5) | 0.71 (0.34-1.49) | 0.369 | 38 (73.1) | 32 (84.2) | 0.57 (0.19-1.74) | 0.327 | 0.749 |
| NIHSS score at 24 h | 10 (4-17) | 9 (5-16) | -0.54 (-2.61-1.53) | 0.609 | 14 (9-20.5) | 12.5 (7-17) | 1.26 (-2.00-4.51) | 0.450 | 0.363 |
| NIHSS score at 5-7 days/discharge | 7 (2-15) | 5 (2-11) | 1.79 (-0.97-4.54) | 0.204 | 11 (5.5-17.5) | 7.5 (3.2-15.5) | 1.23 (-3.10-5.56) | 0.578 | 0.831 |
| EQ-5D-5L index at 90 days | 0.8 (0.2-1) | 0.8 (0.5-1.0) | -0.07 (-0.18-0.04) | 0.220 | 0.6 (0.2-1.0) | 0.8 (0.2-1.0) | -0.03 (-0.21-0.16) | 0.779 | 0.689 |
| Successful reperfusion before thrombectomy on initial DSA (eTICI ≥2b) | 3 (2.9) | 1 (0.9) | 3.50 (0.35-35.25) | 0.287 | 2 (3.8) | 1 (2.6) | 1.55 (0.12-19.34) | 0.733 | 0.643 |
| First-pass eTICI ≥2b | 58 (56.9) | 77 (65.8) | 0.71 (0.41-1.24) | 0.232 | 33 (63.5) | 20 (52.6) | 1.64 (0.69-3.92) | 0.264 | 0.113 |
| First-pass eTICI ≥2c | 44 (43.1) | 52 (44.4) | 0.96 (0.56-1.66) | 0.880 | 26 (50.0) | 14 (36.8) | 1.76 (0.74-4.18) | 0.203 | 0.247 |
| First-pass eTICI 3 | 38 (37.3) | 40 (34.2) | 1.16 (0.66-2.04) | 0.612 | 22 (42.3) | 11 (28.9) | 1.83 (0.74-4.53) | 0.194 | 0.405 |
| Final eTICI ≥2b | 98 (96.1) | 108 (92.3) | 1.66 (0.48-5.77) | 0.423 | 49 (96.1) | 35 (92.1) | 1.96 (0.29-13.19) | 0.487 | 0.886 |
| Final eTICI ≥2c | 84 (82.4) | 94 (80.3) | 1.01 (0.50-2.03) | 0.985 | 38 (74.5) | 30 (78.9) | 0.83 (0.30-2.33) | 0.728 | 0.766 |
| Final eTICI 3 | 73 (71.6) | 70 (59.8) | 1.58 (0.89-2.82) | 0.120 | 32 (62.7) | 27 (71.1) | 0.72 (0.29-1.79) | 0.476 | 0.152 |
| eTICI ≥2b within 45 min of access | 49 (48.0) | 65 (55.6) | 0.77 (0.44-1.35) | 0.366 | 28 (53.8) | 22 (57.9) | 0.82 (0.34-1.99) | 0.661 | 0.913 |
| Groin puncture to eTICI ≥2b, min | 59.5 (35.2-97) | 44 (31-71.2) | 1.25 (1.06-1.49) | 0.010 | 47 (34-100.2) | 39 (25.2-62.5) | 1.44 (1.10-1.88) | 0.009 | 0.409 |
| Groin puncture to eTICI ≥2c/3, min | 59 (37-96) | 50 (32-83) | 1.16 (0.95-1.42) | 0.145 | 65.5 (35.2-88.5) | 53 (29-81.5) | 1.09 (0.79-1.50) | 0.596 | 0.741 |
| Number of thrombectomy attempts | 2 (1-3) | 1 (1-2) | 1.08 (0.93-1.26) | 0.306 | 1 (1-3) | 2 (1-3) | 0.88 (0.69-1.12) | 0.291 | 0.151 |

*Notes:* Adjusted effects compare BGC with conventional guide catheter. For ordinal mRS and favourable binary outcomes, OR>1 favors BGC. For NIHSS and EQ-5D-5L, effects are adjusted mean differences. For procedure-time variables, adjusted geometric mean ratio >1 indicates longer time or more attempts with BGC. *P* for interaction is the treatment-by-collateral interaction. eTICI, expanded Thrombolysis in Cerebral Infarction; mRS, modified Rankin Scale; NIHSS, National Institutes of Health Stroke Scale.

### Secondary Clinical Outcomes

The proportion of patients achieving an mRS score of 0 to 4 at 90 days was lower with BGCs than with conventional guide catheters in both collateral strata. Among patients with good collaterals, the corresponding proportions were 60.8% and 76.9%, respectively (adjusted odds ratio [aOR], 0.49 [95% CI, 0.26-0.93]; nominal *P*=0.029). Among patients with poor collaterals, the corresponding proportions were 55.8% and 71.1%, respectively (aOR, 0.56 [95% CI, 0.21-1.48]; *P*=0.245). However, there was no significant interaction between treatment assignment and collateral status for this outcome (*P* for interaction=0.808).

No significant treatment-by-collateral interactions were observed for the other dichotomized 90-day mRS outcomes, NIHSS outcomes at 24 hours or 5 to 7 days or discharge, or the EQ-5D-5L index at 90 days (all *P* for interaction>0.05; Table 2). Additional exploratory subgroup analyses of treatment effects on achieving an mRS score of 0 to 4 at 90 days revealed no statistically significant interactions across the examined baseline characteristics (**Figure 3**).

**Figure 3.**
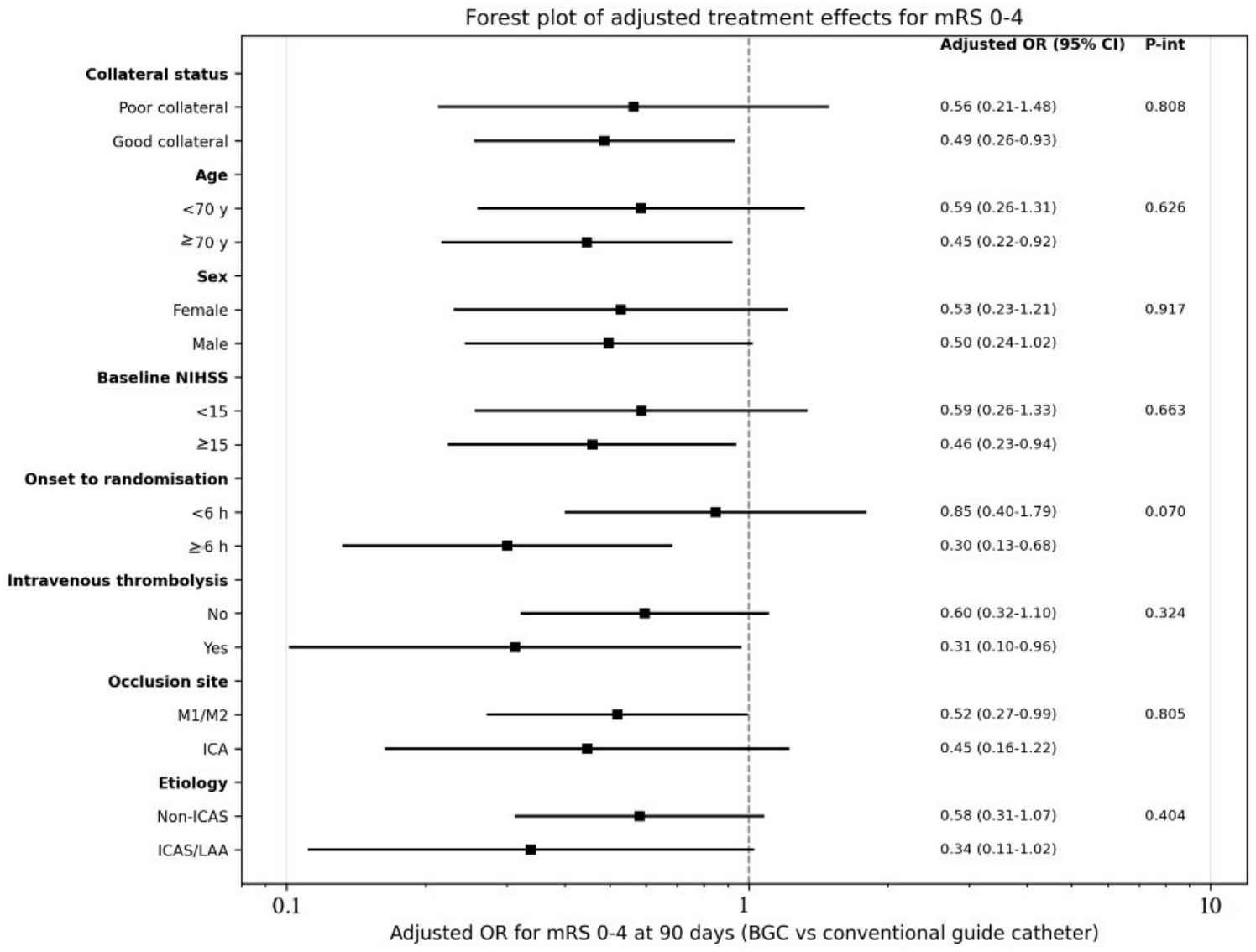
Forest plot of adjusted treatment effects for mRS 0-4 at 90 days. mRS, modified Rankin Scale; NIHSS, National Institutes of Health Stroke Scale; M1/M2, M1/M2 segment of middle cerebral artery; ICAS, internal carotid artery stenosis; LAA, large artery atherosclerosis; BGC, balloon guide catheter. Adjusted ORs compare BGC with conventional guide catheter. OR >1 favors BGC for achieving mRS 0-4. P-int indicates the interaction between treatment and subgroup variable.

### Angiographic and Procedural Outcomes

Among patients with good collaterals, first-pass successful reperfusion (eTICI ≥2b) was achieved in 56.9% of patients assigned to BGC and 65.8% of those assigned to conventional guide catheters (aOR, 0.71 [95% CI, 0.41-1.24]). Among patients with poor collaterals, the corresponding proportions were 63.5% and 52.6%, respectively (aOR, 1.64 [95% CI, 0.69-3.92]). The treatment-by-collateral interaction was not statistically significant (*P* for interaction=0.113).

The median time from groin puncture to successful reperfusion (eTICI ≥2b) was longer with BGC than with conventional guide catheter in both collateral strata: 59.5 versus 44 minutes in patients with good collaterals (adjusted geometric mean ratio, 1.25 [95% CI, 1.06-1.49]; *P*=0.010) and 47 versus 39 minutes in patients with poor collaterals (adjusted geometric mean ratio, 1.44 [95% CI, 1.10-1.88]; *P*=0.009). No significant treatment-by-collateral interaction was observed for this outcome (*P* for interaction=0.409).

There were no statistically significant treatment-by-collateral interactions for the remaining angiographic and procedural outcomes, including final reperfusion, successful reperfusion within 45 minutes of arterial access, and the number of thrombectomy attempts (**Table 2**).

### Safety Outcomes

Overall, all-cause mortality at 90 days was 17.3% (38/219) among patients with good collaterals and 22.2% (20/90) among those with poor collaterals. Mortality was numerically higher with BGC than with conventional guide catheter in both the good collateral group (20.6% versus 14.5%; aOR, 1.40 [95% CI, 0.67-2.93]) and the poor collateral group (26.9% versus 15.8%; aOR, 1.74 [95% CI, 0.57-5.30]), without a significant treatment-by-collateral interaction (*P* for interaction=0.749).

Among patients with good collaterals, symptomatic intracranial hemorrhage occurred in 8.8% of patients assigned to BGC and 10.3% of those assigned to conventional guide catheter (aOR, 0.85 [95% CI, 0.34-2.13]). Among patients with poor collaterals, the corresponding proportions were 25.0% and 10.5%, respectively (aOR, 2.55 [95% CI, 0.74-8.80]). No significant treatment-by-collateral interactions were observed for symptomatic intracranial hemorrhage (*P* for interaction=0.162) or any intracranial hemorrhage (*P* for interaction=0.619). Vasospasm was observed exclusively among patients assigned to BGC, occurring in 4 patients (3.9%) with good collaterals and 3 patients (5.8%) with poor collaterals. Model-based treatment effect estimates and interaction tests were not available for this outcome because of sparse events. No statistically significant treatment-by-collateral interactions were detected for the other procedural complications for which interaction estimates were available (**Table 3**).

**Table 3.** Procedural and safety outcomes by collateral subgroup and treatment.

| Safety outcome | Good collateral group |  |  |  | Poor collateral group |  |  |  | *P* for interaction |
|  | BGC | Conventional guide catheter | Adjusted OR (95% CI) | *P* | BGC | Conventional guide catheter | Adjusted OR (95% CI) | *P* |  |
|---|---|---|---|---|---|---|---|---|---|
| All-cause mortality at 90 days | 21 (20.6) | 17 (14.5) | 1.40 (0.67-2.93) | 0.369 | 14 (26.9) | 6 (15.8) | 1.74 (0.57-5.30) | 0.327 | 0.749 |
| Any intracranial haemorrhage | 32 (31.4) | 36 (30.8) | 1.00 (0.55-1.81) | 0.994 | 24 (46.2) | 14 (36.8) | 1.31 (0.54-3.17) | 0.553 | 0.619 |
| Symptomatic intracranial haemorrhage | 9 (8.8) | 12 (10.3) | 0.85 (0.34-2.13) | 0.724 | 13 (25.0) | 4 (10.5) | 2.55 (0.74-8.80) | 0.140 | 0.162 |
| Any procedural complication | 24 (23.5) | 28 (23.9) | 1.00 (0.53-1.88) | 0.997 | 17 (32.7) | 9 (23.7) | 1.53 (0.59-3.98) | 0.385 | 0.468 |
| Vessel dissection | 4 (3.9) | 4 (3.4) | 1.14 (0.27-4.80) | 0.854 | 1 (1.9) | 1 (2.6) | 0.70 (0.04-12.51) | 0.811 | 0.767 |
| Contrast extravasation | 1 (1.0) | 2 (1.7) | NA | NA | 0 (0.0) | 0 (0.0) | NA | NA | NA |
| Distal embolisation | 14 (13.7) | 13 (11.1) | 1.24 (0.54-2.81) | 0.614 | 8 (15.4) | 4 (10.5) | 1.55 (0.42-5.69) | 0.507 | 0.773 |
| Embolisation into a new territory | 4 (3.9) | 4 (3.4) | 1.15 (0.27-4.87) | 0.852 | 1 (1.9) | 2 (5.3) | 0.30 (0.02-3.78) | 0.352 | 0.366 |
| Access complication | 2 (2.0) | 4 (3.4) | 0.62 (0.11-3.66) | 0.600 | 1 (1.9) | 3 (7.9) | 0.23 (0.02-2.54) | 0.232 | 0.515 |
| Vasospasm | 4 (3.9) | 0 (0.0) | NA | NA | 3 (5.8) | 0 (0.0) | NA | NA | NA |

*Notes:* Safety estimates are exploratory. Adjusted ORs compare BGC with conventional guide catheter and were estimated using logistic regression adjusted for age, baseline NIHSS score, prestroke mRS, onset-to-randomisation time, and preferred thrombectomy strategy. *P* values compare BGC versus conventional guide catheter within each collateral subgroup; *P* for interaction tests the treatment-by-collateral interaction. Vasospasm is sparse and should be interpreted using counts rather than model-based ORs.

### Sensitivity Analysis

Among 309 participants, collateral grades 0, 1, 2, 3, and 4 were observed in 13, 77, 105, 92, and 22 patients, respectively. No significant linear treatment-by-grade interaction was observed for 90-day ordinal mRS (ratio of adjusted common odds ratios per 1-grade increase, 0.93 [95% CI, 0.62–1.38]; P =0.708) or mRS 0– 4 (0.76 [95% CI, 0.44–1.30]; P =0.308) (**sTable 1**). No estimated interaction met the nominal .05 significance threshold for the other evaluated outcomes; the smallest interaction P value was .062 for first-pass eTICI ≥2b (0.63 [95% CI, 0.39–1.02]) (**sTable 2**). These findings were consistent with the primary dichotomized analysis, although clinically important or nonlinear effect modification cannot be excluded.

## Discussion

In this post hoc analysis of the PROTECT-MT randomized trial, we found no statistically significant evidence that prethrombectomy angiographic collateral status modified the treatment effect of BGC versus conventional guide catheter on 90-day functional outcomes in patients with acute ischemic stroke due to anterior circulation LVO. The point estimates for the primary outcome favored conventional guide catheters in both collateral strata. BGC use was associated with longer times from groin puncture to successful reperfusion in both strata, whereas no significant treatment-by-collateral interactions were observed for angiographic or safety outcomes for which interaction estimates were available. These findings suggest that angiographic collateral status alone may be insufficient to identify patients who would benefit from BGC use during EVT.

Previous observational studies and meta-analyses have associated BGC use with improved reperfusion, reduced distal embolization, and better functional outcomes.^5–7^ However, these potential benefits were not consistently observed in more recent studies, particularly when contemporary thrombectomy techniques incorporating aspiration catheters were used.^17,18^ The PROTECT-MT trial demonstrated worse functional outcomes with BGC than with conventional guide catheter, challenging the presumed clinical benefits of proximal flow arrest.^8^ Our findings extend these observations by showing that the direction of the estimated treatment effect was unfavorable to BGC use in both collateral strata, although the subgroup-specific estimates were imprecise. Furthermore, the lower odds of achieving an mRS score of 0 to 4 with BGC in patients with good collaterals should be interpreted cautiously, given the exploratory nature of this secondary outcome and the absence of a significant treatment-by-collateral interaction.

The relationship between collateral circulation and BGC use is biologically complex. Favorable collateral circulation may preserve tissue viability, limit ischemic core growth, and facilitate thrombus retrieval by increasing retrograde pressure distal to the occlusion.^10–12^ Although proximal flow arrest combined with aspiration may reduce thrombus fragmentation and improve retrieval efficiency,^6,19^ it may also compromise collateral perfusion during thrombectomy.^8,14^ An in vitro study demonstrated a progressive reduction in collateral blood flow with the advancement of thrombectomy devices, with more pronounced flow reduction in the absence of the anterior communicating artery.^14^ Consequently, the hemodynamic consequences of BGC use may depend not only on the angiographic grade of collateral circulation but also on its anatomical sources, the configuration of the circle of Willis, and the duration of flow arrest. The lack of a significant interaction in our analysis does not exclude these potential mechanisms, because a single prethrombectomy collateral grade may not adequately capture dynamic changes in cerebral perfusion during the procedure.

An interesting observation was the difference in the direction of the estimated treatment effects on first-pass successful reperfusion between collateral strata. Although first-pass successful reperfusion was numerically more frequent with BGC in patients with poor collaterals, the opposite pattern was observed in those with good collaterals. Nevertheless, neither the subgroup-specific treatment effects nor the interaction reached statistical significance. Moreover, the numerical angiographic advantage observed in patients with poor collaterals did not correspond to better functional outcomes. In the ProFATE randomized trial, temporary proximal flow arrest increased the rate of first-pass complete reperfusion and reduced embolization into new vascular territories, but did not significantly improve final near-complete or complete reperfusion or 90-day functional outcomes.^9^ These observations highlight the potential dissociation between procedural efficacy and clinical recovery. In the present analysis, the longer time from groin puncture to successful reperfusion with BGC in both collateral strata may represent one possible explanation for the absence of functional benefit. However, whether procedural delays or changes in collateral perfusion mediated the unfavorable functional outcomes remains unknown.

Regarding safety, mortality was numerically higher with BGC in both collateral strata. In patients with poor collaterals, symptomatic intracranial hemorrhage occurred more frequently with BGCs than with conventional guide catheters (25.0% versus 10.5%). Although this observation raises the possibility that patients with limited collateral reserve may be more vulnerable to additional ischemic insults during proximal flow arrest, the wide confidence interval and nonsignificant interaction preclude definitive conclusions. Interestingly, rapid local ischemic postconditioning after successful reperfusion has been investigated as a potential neuroprotective strategy.^20,21^ However, postreperfusion ischemic conditioning differs fundamentally from proximal flow arrest during thrombus retrieval in its timing, physiological context, and therapeutic purpose. Its potential neuroprotective effects should not be extrapolated to the safety of BGC use before reperfusion.

From a clinical perspective, the optimal role of BGC during EVT remains uncertain, as acknowledged in the 2026 American Heart Association/American Stroke Association guidelines.^2^ Our findings do not provide sufficient evidence to support guide catheter selection solely on the basis of prethrombectomy collateral status. Future studies should investigate whether collateral anatomy, dynamic cerebral perfusion, and procedural characteristics can better identify patients in whom proximal flow arrest may be beneficial or detrimental.

Several limitations should be acknowledged. First, this was a post hoc analysis of a prematurely terminated randomized trial, with a relatively small sample size, particularly in the poor collateral group. The limited precision of the subgroup estimates and the low power to detect interactions preclude exclusion of clinically important treatment effect heterogeneity. Findings from the secondary and safety analyses should therefore be considered exploratory. Second, patients without assessable collateral data were excluded, potentially introducing selection bias. Moreover, collateral status was assessed after randomization, and the possibility that the assigned catheter or procedural factors influenced the angiographic assessment cannot be excluded. Third, collateral status was dichotomized using the ASITN/SIR grading system, potentially obscuring differences across individual collateral grades. The anatomical sources of collateral circulation and dynamic changes in collateral perfusion during BGC inflation were not evaluated, limiting mechanistic interpretation. Fourth, heterogeneity in thrombectomy techniques, guide catheter characteristics, and ancillary devices may have influenced procedural and clinical outcomes. Consequently, the effects of BGC assignment cannot be attributed exclusively to proximal flow arrest. Finally, the parent trial was conducted exclusively in China, where intracranial atherosclerotic disease is relatively prevalent. The generalizability of these findings to other populations and contemporary thrombectomy devices requires further investigation.

## Conclusions

In this post hoc analysis of PROTECT-MT, no statistically significant evidence was identified that prethrombectomy angiographic collateral status modified the efficacy or safety of BGC versus conventional guide catheter during EVT. Given the limited precision of the estimates, clinically important effect modification cannot be excluded. These findings do not support collateral status alone as a basis for guide catheter selection. Further prospective studies incorporating detailed collateral anatomy and dynamic perfusion assessment are warranted.

## Acknowledgments

The PROTECT-MT trial was funded by the National Natural Science Foundation of China (82071278 and 82371313), Shanghai Hospital Development Center (SHDC2022CR019), Biopharma Industry Promotion Center Shanghai (FW2023CYBG01), and Ton-bridge Medical Technology. All authors declared no conflict of interest.

## Notes

### Competing Interest Statement

The authors have declared no competing interest.

### Clinical Trial

Registration: https://clinicaltrials.gov/study/NCT05592054;

### Author Declarations

Shanghai Changhai Hospital Medicine Ethics Committee

## References

1. Powers WJ, Rabinstein AA, Ackerson T, et al. Guidelines for the early management of patients with acute ischemic stroke: 2019 update to the 2018 guidelines for the early management of acute ischemic stroke: a guideline for healthcare professionals from the American Heart Association/American Stroke Association. Stroke. 2019;50(12):e344–e418. DOI:10.1161/STR.0000000000000211

2. Prabhakaran S, Gonzalez NR, Zachrison KS, et al. 2026 Guideline for the early management of patients with acute ischemic stroke: a guideline from the American Heart Association/American Stroke Association. Stroke. 2026;57(8):e316–e436. DOI:10.1161/STR.0000000000000513

3. Goyal M, Menon BK, van Zwam WH, et al. Endovascular thrombectomy after large-vessel ischaemic stroke: a meta-analysis of individual patient data from five randomised trials. Lancet. 2016;387(10029):1723–1731. DOI: 10.1016/S0140-6736(16)00163-X

4. Majoie CB, Cavalcante F, Gralla J, et al. Value of intravenous thrombolysis in endovascular treatment for large-vessel anterior circulation stroke: individual participant data meta-analysis of six randomised trials. Lancet. 2023;402(10406):965–974. DOI: 10.1016/S0140-6736(23)01142-X

5. Nguyen TN, Malisch T, Castonguay AC, et al. Balloon guide catheter improves revascularization and clinical outcomes with the Solitaire device: analysis of the North American Solitaire Acute Stroke Registry. Stroke. 2014;45(1):141–5. DOI: 10.1161/STROKEAHA.113.002407

6. Zaidat OO, Mueller-Kronast NH, Hassan AE, et al. Impact of Balloon guide catheter use on clinical and angiographic outcomes in the STRATIS stroke thrombectomy registry. Stroke. 2019;50(3):697–704. DOI:10.1161/STROKEAHA.118.021126

7. Pederson JM, Hardy N, Lyons H, et al. Comparison of balloon guide catheters and standard guide catheters for acute ischemic stroke: an updated systematic review and meta-analysis. World Neurosurg. 2024;185:26–44. DOI:10.1016/j.wneu.2024.01.110

8. Liu J, Zhou Y, Zhang L, et al. Balloon guide catheters for endovascular thrombectomy in patients with acute ischaemic stroke due to large-vessel occlusion in China (PROTECT-MT): a multicentre, open-label, blinded-endpoint, randomised controlled trial. Lancet. 2024;404(10468):2165–2174. DOI:10.1016/S0140-6736(24)02315-8

9. Dhillon PS, Butt W, Podlasek A, et al. Effect of proximal blood flow arrest during endovascular thrombectomy (ProFATE): a multicenter, blinded-end point, randomized clinical trial. Strok. 2025;56(2):371–379. DOI:10.1161/STROKEAHA.124.049715

10. Berkhemer OA, Jansen IG, Beumer D, et al. Collateral status on baseline computed tomographic angiography and intra-arterial treatment effect in patients with proximal anterior circulation stroke. Stroke. 2016;47(3):768–776. DOI:10.1161/STROKEAHA.115.011788

11. Lin L, Yang J, Chen C, et al. Association of collateral status and ischemic core growth in patients with acute ischemic stroke. Neurology. 2021;96(2):e161–e170. DOI:10.1212/WNL.0000000000011258

12. Seymour T, Kobeissi H, Ghozy S, et al. Under (back) pressure: better collateral flow may facilitate clot removal in ischemic stroke: a systematic review and meta-analysis. Interv Neuroradiol. 2026;32(3):706–712. DOI:10.1177/15910199231166739

13. Yang J, He Y, Jiang C, et al. Collateral status may modify the effect of methylprednisolone in endovascular treatment for acute ischemic stroke: a post hoc analysis of the MARVEL randomized trial. Int J Surg. 2026,;112(2):3770–3778. DOI:10.1097/JS9.0000000000003924

14. Requena M, Li J, Tiberi R, et al. Impact on collateral flow of devices used for endovascular treatment of stroke: an in-vitro flow model. J Neurointerv Surg. 2024;16(10):1042–1045. DOI:10.1136/jnis-2023-020602.

15. Higashida RT, Furlan AJ, Roberts H, et al. Trial design and reporting standards for intra-arterial cerebral thrombolysis for acute ischemic stroke. Stroke. 2003;34(8):e109–e137. DOI:10.1161/01.STR.0000082721.62796.09

16. Von Kummer R, Broderick JP, Campbell BC, et al. The Heidelberg Bleeding Classification: classification of bleeding events after ischemic stroke and reperfusion therapy. Stroke. 2015;46(10):2981–2986. DOI:10.1161/STROKEAHA.115.010049

17. Knapen RRMM, Goldhoorn RB, Hofmeijer J, et al. Balloon guide catheter versus non-balloon guide catheter: a MR CLEAN registry analysis. Stroke Vasc Interv Neurol. 2024;4(4):e001103. DOI:10.1161/SVIN.123.001103

18. Bourcier R, Marnat G, Labreuche J, et al. Balloon guide catheter is not superior to conventional guide catheter when stent retriever and contact aspiration are combined for stroke treatment. Neurosurgery. 2020;88(1):E83–E90. DOI:10.1093/neuros/nyaa315

19. Maegerlein C, Mönch S, Boeckh-Behrens T, et al. PROTECT: PRoximal balloon Occlusion TogEther with direCt Thrombus aspiration during stent retriever thrombectomy-evaluation of a double embolic protection approach in endovascular stroke treatment. J Neurointerv Surg. 2018;10(8):751–755. DOI:10.1136/neurintsurg-2017-013558

20. Deng J, He G, Yi T, et al. Neuroprotective effects of rapid local ischemic postconditioning in successful endovascular thrombectomy patients. Stroke. 2024;55(12):2896–2900. DOI:10.1161/STROKEAHA.124.047674

21. Deng J, Yi T, Tao Y, et al. Safety of rapid local ischemic postconditioning after thrombectomy in acute stroke: a dose-finding trial (RAPID SAVE). Stroke. 2026;57(7):1950–1959. DOI:10.1161/STROKEAHA.126.055708

